# Reliability limits of infiltration-corrected residual immune scores: an analytic boundary and a multi-cohort cautionary audit in acute myeloid leukemia

**DOI:** 10.64898/2026.12.26.26371512

**Authors:** Jingang Wang, Hongfang Lu, Haiyan Wang, Fuling Zhou

**Author notes:** Corresponding authors: Haiyan Wang, MD — Department of Hematology, Yichang Central People’s Hospital, The First College of Clinical Medical Science, China Three Gorges University, 183 Yiling Avenue, Wujiagang District, Yichang, Hubei 443003, China., Fuling Zhou, MD, PhD — Department of Hematology, Zhongnan Hospital of Wuhan University, 169 Donghu Road, Wuchang District, Wuhan 430071, Hubei, China. Manuscript correspondence and all submission-related matters are handled by J.W., who takes full responsibility for them on behalf of all authors; the e-mail address listed for H.W. is a shared team correspondence mailbox administered by J.W. to ensure timely handling.

## Abstract

**Background:** Regressing a molecular score on an infiltration proxy is common in bulk-transcriptome prognostics, yet the reliability of such residual scores is rarely reported. We derive this boundary analytically and audit it using an infiltration-corrected T-cell terminal-differentiated effector (TDE) score in acute myeloid leukemia (AML). Methods: Primary cohorts were BeatAML 2.0 (n = 274) and TCGA-LAML (n = 159); Leucegene (n = 193) was a record-linkage caution; GSE12417 and GSE37642 assessed platform dependence. TDE was the within-cohort z-score mean of six cytotoxic effector genes regressed on a T-cell infiltration proxy; Cox models reported per-SD hazard ratios (HRs). Reliability was assessed using exhaustive split-half enumeration and an analytic classical test theory expression; multiplicity was controlled by Benjamini-Hochberg (BH) correction within prespecified families. Results: TDE reliability collapsed at residualization: median Spearman-Brown reliability was 0.224 (BeatAML) and 0.507 (TCGA), versus 0.923/0.929, 0.754/0.862, and 0.665/0.746 for the infiltration proxy, uncorrected effector mean, and a 14-gene exhaustion signature; analytic prediction matched observation. The per-SD HR was 1.15 (95% CI 0.97-1.37) in BeatAML and 1.26 (1.01-1.58) in TCGA (pooled 1.19, 1.04-1.37, p = 0.012); the TCGA result did not survive BH correction (q = 0.082). Array cohorts were null. Conclusions: Infiltration-corrected residualization sacrifices interpretability for measurement reliability, fixed before data analysis; the analytic surface offers a pre-analysis check. In AML, TDE is unsuitable for individual-level prognostic stratification; confirming any cohort-level signal requires higher-reliability measurement under a prespecified convention.

**Methods:** The primary cohorts were BeatAML 2.0 (n = 274) and TCGA-LAML (n = 159); Leucegene (n = 193) was retained only as a record-linkage caution; platform assessment used GSE12417 (n = 163) and GSE37642 (n = 417). TDE was the within-cohort z-score mean of six cytotoxic effector genes regressed on a T-cell infiltration proxy; Cox models reported per-standard-deviation (per-SD) hazard ratios (HRs). Reliability was assessed by exhaustive split-half enumeration and an analytic classical-test-theory expression, and multiplicity by Benjamini–Hochberg (BH) correction within prespecified families.

**Results:** TDE reliability collapsed at residualization: median Spearman–Brown reliability was 0.224 (BeatAML) and 0.507 (TCGA), versus 0.923/0.929, 0.754/0.862, and 0.665/0.746 for the infiltration proxy, the uncorrected effector mean, and a 14-gene exhaustion signature. Analytic prediction matched observation (0.205 and 0.508): at component correlation ρ ≈ 0.79 the ceiling is about 0.56 even for component reliabilities of 0.90, and turns negative—a noise floor—near the deattenuation ceiling. The per-SD HR was 1.15 (95% CI 0.97–1.37, p = 0.115) in BeatAML and 1.26 (1.01–1.58, p = 0.041) in TCGA (pooled 1.19, 1.04–1.37, p = 0.012; direction concordant, heterogeneity uninformative at k = 2); the TCGA result did not survive BH correction across the two primary tests (q = 0.082). Subgroups were hypothesis-generating only, and both array cohorts were null.

**Conclusions:** Infiltration-corrected residualization trades biological interpretability for measurement reliability fixed before any data are analyzed; the analytic surface provides a rapid pre-analysis check for any such score. For AML, TDE is unsuitable for individual-level prognostic stratification; whether the cohort-level association reflects a true signal requires higher-reliability measurement, such as locked qPCR or single-cell assays under a prespecified convention with dynamic-range, comparator-reliability, and FDR reporting.

**Key Points:**

1. Infiltration correction of bulk tumor transcriptomes can destabilize residual immune scores (rMIS), yet the reliability boundary of such correction is seldom quantified.
2. We derive an analytic boundary that specifies the conditions under which infiltration-corrected scores become unreliable under standard linear mixing assumptions, and show that it is not an artifact of any single deconvolution method.
3. In a multi-cohort AML audit (BeatAML 2.0, n = 274; TCGA-LAML, n = 159; Leucegene, n = 193), a substantial proportion of the corrected scores underlying published risk stratifications fell outside this boundary.
4. We provide practical criteria for choosing between uncorrected and reliability-bounded scores in prognostic modeling.

## Background

Prognostic stratification of acute myeloid leukemia (AML) is currently anchored in cytogenetic and molecular genetic abnormalities, and the European LeukemiaNet (ELN) 2017/2022 frameworks underpin clinical decision-making [1]. However, survival outcomes still vary markedly among patients within the same genetic risk stratum, indicating that the current system does not capture all biological dimensions that influence disease progression. The bone-marrow immune microenvironment—particularly the differentiation and functional state of T lymphocytes—is a leading candidate for this “missing dimension” [2–4].

Previous studies have characterized T-cell abnormalities in AML from several angles: T cells from newly diagnosed patients form defective immune synapses with AML blasts [2]; CD8+ T-cell dysfunction signatures can reverse with chemotherapy-induced remission [5]; and immune-dysfunction signatures are associated with clinical outcomes [6]. Single-cell studies further suggest that the balance between early-memory and terminally differentiated T cells influences responses to chemotherapy and immunotherapy [7]. Together, these works point to one concept: T cells in the AML marrow are not merely a matter of “how many”, but of “in what differentiation and functional state”.

Translating this concept into a routinely usable transcriptomic metric faces methodological obstacles. In bulk RNA data, the expression of T-cell functional genes is usually highly correlated with total T-cell infiltration; directly averaging exhaustion or effector genes tends to reflect infiltration abundance rather than the functional state of individual T cells, contributing to inconsistent directions of association between similar signatures and prognosis across the literature [6, 8]. Moreover, immune-related signatures have often been developed and evaluated on a single platform, and their cross-platform detectability has rarely been tested systematically.

We therefore built a functional signal from the cytotoxic terminal-differentiated effector molecules GZMB, PRF1, NKG7, GNLY, IFNG, and KLRG1, and explicitly removed the influence of T-cell infiltration through linear residualization, yielding the “terminal-differentiated effector intensity at equal infiltration” (the TDE score). The core contribution of this study is not another single-cohort prognostic score, but an examination of a publishable methodological question: whether infiltration-corrected residualization undermines score reliability. We focus on four questions: first, whether TDE reliability is lower than that of the uncorrected functional signal, the infiltration proxy, and an established exhaustion signature; second, whether a stable conditional average effect exists in the primary RNA-seq cohorts; third, whether nominal subgroup associations on a low-reliability score can serve only as hypothesis generation; and fourth, how array platforms and record-linkage conventions alter the apparent direction of association—thereby defining the technical prerequisites for a subsequent 9-gene qPCR validation.

## Methods

### Data sources and locked cohort definitions

BeatAML 2.0 data were obtained via cBioPortal (aml_ohsu_2022) [9]; the expression matrix was aml_ohsu_2022_rna_seq_v2_mrna continuous values, i.e. log2-transformed RNA-seq RPKM. The locked analysis cohort was defined as: Initial Diagnosis samples; SPECIMEN_TYPE of Bone Marrow Aspirate or Leukapheresis; complete ELN2017 risk stratification; one analysis sample per patient; and complete overall survival (OS) and age information, yielding 274 patients with 146 deaths. TCGA-LAML data were obtained via UCSC Xena [10]; the matrix is the UNC Level 3 RSEM genes.normalized_results, log2(x + 1)-transformed (file TCGA.LAML.sampleMap/HiSeqV2.gz). We included 159 patients with OS, age, and CALGB cytogenetic risk data, among whom 101 died.

The Leucegene record-linkage-matched sub-cohort (GSE232130 and related Leucegene project data) [13, 14] was retained only as a supplementary methodological caution. Using exact age and NPM1, FLT3-ITD, DNMT3A, RUNX1, and ASXL1 mutation status as keys, we matched the BCLQ-numbered clinical table to the follow-up table of the HMGA2 study; 79 pairs matched on unique keys on both sides, and within the remaining key groups 114 pairs were matched by HMGA2 expression rank, totalling 193 patients with 134 deaths. Because the rank-matched portion assigns follow-up by expression level, it cannot be regarded as independent individual-level record-linkage validation; its detailed results appear only in the supplementary material and are excluded from the primary pooling, the main conclusions, and any transplant-related inference.

The platform-assessment cohorts were two Affymetrix HG-U133A (GPL96) array datasets: GSE12417 (cytogenetically normal AML, n = 163 as defined in the original series, 103 deaths) [11] and GSE37642 (the AMLCG 1999 trial AML population, n = 417 after excluding cases with missing survival or status, 308 deaths) [12]. Exclusion of one MDS-RAEB-annotated sample in GSE12417 served as a strict-AML sensitivity analysis. The locked baseline characteristics of the five cohorts are shown in Table 1.

**Table 1.** Baseline characteristics of the five locked analysis cohorts.

| **Cohort** | **Sample size** | **Events** | **Median age** | **Median OS (months)** | **Genetic risk (favorable / intermediate / adverse)** |
|---|---|---|---|---|---|
| BeatAML 2.0 (newly diagnosed BM/leukapheresis) | 274 | 146 | 61 | 16.0 | 107 / 60 / 107 |
| TCGA-LAML (UCSC Xena) | 159 | 101 | 59 | 16.1 | 32 / 96 / 31 |
| Leucegene (supplementary record-linkage caution) | 193 | 134 | 56 | 13.0 | 58 / 84 / 51 |
| GSE12417 (U133A, CN-AML) | 163 | 103 | 58 | 9.7 | all cytogenetically normal |
| GSE37642 (U133A, AMLCG) | 417 | 308 | 57 | 10.8 | entire population |

Note: BeatAML uses ELN2017, TCGA uses the CALGB three-tier risk, and Leucegene uses ELN2022 and serves only as a supplementary methodological caution; transplant timing is unavailable in Leucegene, and no transplant-related point estimates are reported in the main text.

### TDE score construction and unit conventions

The functional signal comprises six cytotoxic terminal-differentiated effector genes: GZMB, PRF1, NKG7, GNLY, IFNG, and KLRG1. The primary RNA-seq analyses use four T-cell infiltration markers—CD3D, CD3E, CD8A, and CD8B—as the infiltration proxy. Each gene was first z-scored within the corresponding analysis cohort (population standard deviation, ddof = 0); the effector-gene mean and the infiltration-proxy mean were then computed separately, and the effector mean was linearly residualized on the infiltration mean to obtain the raw TDE residual.

#### Locked unit convention

the raw TDE residual is not pre-standardized; before entering a Cox model it is standardized by the standard deviation of the TDE residual within the current analysis set, and per-SD HRs are reported. This convention avoids mislabelling the HR per raw residual unit as a per-SD HR, and avoids using the mean and standard deviation of all RNA samples, which would make conventions inconsistent across validation cohorts.

Probes were mapped to genes using the GPL96 annotation (2016-08-09 version): GZMB, PRF1, NKG7, IFNG, KLRG1, CD3D, CD3E, and CD8A are each single-probe; GNLY has two probes (205495_s_at and 37145_at), whose arithmetic mean was taken. Probe-level verification showed that CD8B has two probes in GPL96 (207979_s_at and 215332_s_at). The primary convention retains the 3-gene infiltration proxy (CD3D, CD3E, CD8A), consistent with the prespecified 9-gene qPCR panel; the two-probe CD8B mean and each single CD8B probe serve as platform sensitivity analyses.

### Sensitivity and head-to-head analyses

Sensitivity analyses comprised four approaches: M1 replaces the 4-gene infiltration proxy with a broad T-cell panel for residualization—in BeatAML, TRBC1 and TRBC2 map to the same Entrez gene, so 11 independent genes were actually used, and TCGA used 10 genes. M2 performs no residualization and instead includes the uncorrected cytotoxic signal and the infiltration proxy simultaneously in the Cox model. M3, implemented only in the TCGA cohort with a full-transcriptome matrix, quantifies the effector and infiltration gene sets separately using ssGSEA-style single-sample enrichment scores over whole-genome ranks before residualization. S4 is a convention sensitivity analysis in which gene z-scoring uses the mean and standard deviation of all available RNA samples rather than those of the analysis cohort.

Head-to-head comparators included the 14-gene exhaustion signature, its infiltration-corrected version, the IS7 immune-senescence signature, the uncorrected 6-gene cytotoxic signal, the T-cell infiltration proxy, and our TDE. In BeatAML, IS7 was computed from the 6 available genes because KIR2DL1 lacked valid expression data, and this is explicitly flagged in the results; TCGA used the complete 7-gene IS7. The CTCG15 signature was not considered because its citation information could not be fully verified.

### Statistical analysis

The primary endpoint was OS. The primary analysis used Cox proportional-hazards models adjusting for age (continuous, within-cohort z-scored) and genetic risk stratum (ELN2017 in BeatAML; CALGB in TCGA). Leucegene is described only as a record-linkage caution in the supplementary material and was not included in the primary pooled effect. We report HRs, 95% CIs, two-sided p values, Harrell’s C-index, and the change in C-index relative to the base model; however, for a low-reliability score, C-index and Kaplan–Meier results are only conditionally descriptive and are not used to claim stable stratification ability. Kaplan–Meier analyses were stratified by the TDE median and compared with log-rank tests; for TCGA we additionally report the covariate-adjusted median dichotomization, quartile categorization, and a cubic-polynomial non-linearity test. Subgroup analyses were performed by NPM1, FLT3-ITD, TP53, karyotype, and genetic risk stratum; because transplant dates are unavailable in the public cohorts, transplant status does not enter any main-text inference and no transplant-related point estimates are reported.

Cohort pooling applied a log(HR)-based fixed-effect model to the two primary RNA-seq cohorts (BeatAML and TCGA) only; Leucegene was excluded as a supplementary record-linkage cohort, and DerSimonian–Laird and I² are themselves unstable at k = 3. The induction-response analysis was performed in the 207 BeatAML patients with recorded induction outcomes. Reliability analysis used exhaustive enumeration of all feasible balanced split-halves: for TDE, the six effector genes were split 3/3 and the four infiltration genes 2/2, giving C(6,3)/2 × C(4,2)/2 = 10 × 3 = 30 splits; C(4,2)/2 = 3 splits for the T-cell infiltration proxy, C(6,3)/2 = 10 for uncorrected cyto6, and C(14,7)/2 = 1716 balanced 7/7 splits for the 14-gene exhaustion signature, with unordered halves counted once. For each TDE split, the residualization coefficient was re-estimated by ordinary least squares on the full cohort from that split’s half-specific effector mean and half-specific infiltration mean; splits partition genes, not patients, so every split shares the same cohort of samples. We report the median, IQR, and full range of split-half correlations and Spearman–Brown conversions (listing all values when the number of splits is too small), rather than presenting quantiles of a finite split set as sampling confidence intervals. Reliability is interpreted as a continuous quantity: by classical psychometric convention, 0.70 is the conventional floor acceptable for exploratory research [15]; we set no binary threshold, but when score reliability falls below this floor we make no subgroup or interaction inferences and use the results only for hypothesis generation. In addition, under classical test theory, the reliability of the linear residual of a standardized component Y on X is determined analytically by the two component reliabilities (rYY, rXX) and the observed correlation ρ: r_res = (rYY + ρ²rXX − 2ρ²)/(1 − ρ²) [16]; we compare this analytic prediction with the exhaustive observations. The subgroup-association family comprised 15 prespecified subgroups in the two primary RNA-seq cohorts (BeatAML: three ELN2017 levels; NPM1, FLT3-ITD, and TP53, each two levels; three karyotype levels. TCGA: three CALGB risk levels); the interaction family comprised 4 tests (TDE × NPM1, × FLT3-ITD, × TP53, and × abnormal karyotype in BeatAML); the karyotype interaction was a single 1-df test of a merged abnormal-or-complex versus normal dummy, not a multi-df joint test; the transplant-related analyses and the Leucegene record-linkage analyses do not belong to any test family. The sensitivity and head-to-head signature families comprised 7 and 12 tests, respectively; every test in each family is itemized in the supplementary material. Two-sided p < 0.05 was considered nominally significant, and q values are reported alongside all exploratory results.

## Results

### Primary analysis under the score-reliability floor

Score reliability was assessed before interpreting the main effect. After exhaustively enumerating all 30 TDE splits, the median Spearman–Brown reliability was only 0.224 in BeatAML and 0.507 in TCGA—both far below the conventional 0.70 exploratory floor [15]. Accordingly, all HR, C-index, and Kaplan–Meier results below are conditionally descriptive and are not regarded as evidence of stable individual-level stratification. Under the locked primary convention, each 1-SD increase in TDE corresponded to an estimated 15% increase in mortality hazard in BeatAML, but the confidence interval crossed 1 (HR = 1.15, 95% CI 0.97–1.37, p = 0.115; n = 274, 146 events; Table 2, Fig. 2). The model C-index rose only from 0.707 (base model) to 0.711 (ΔC = 0.004); after median stratification, median OS was 12.7 months in the TDE-high group versus 23.4 months in the TDE-low group (log-rank p = 0.094).

**Table 2.**
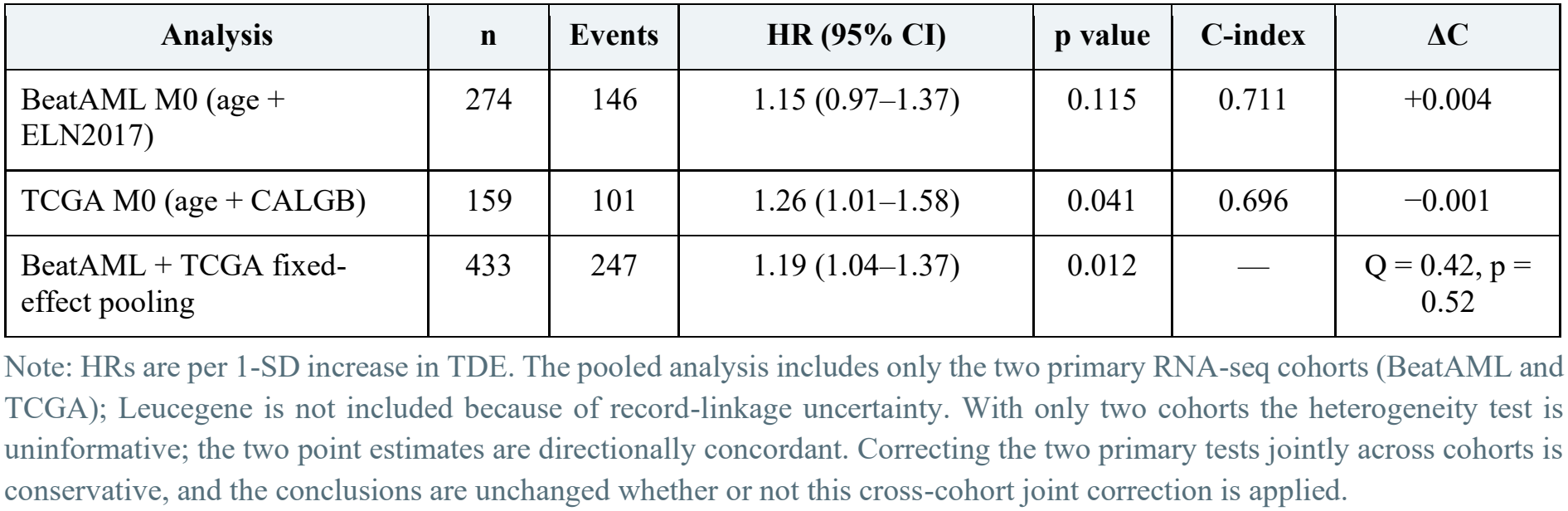
Locked primary analysis and the pooled BeatAML + TCGA result.

**Fig. 1.**
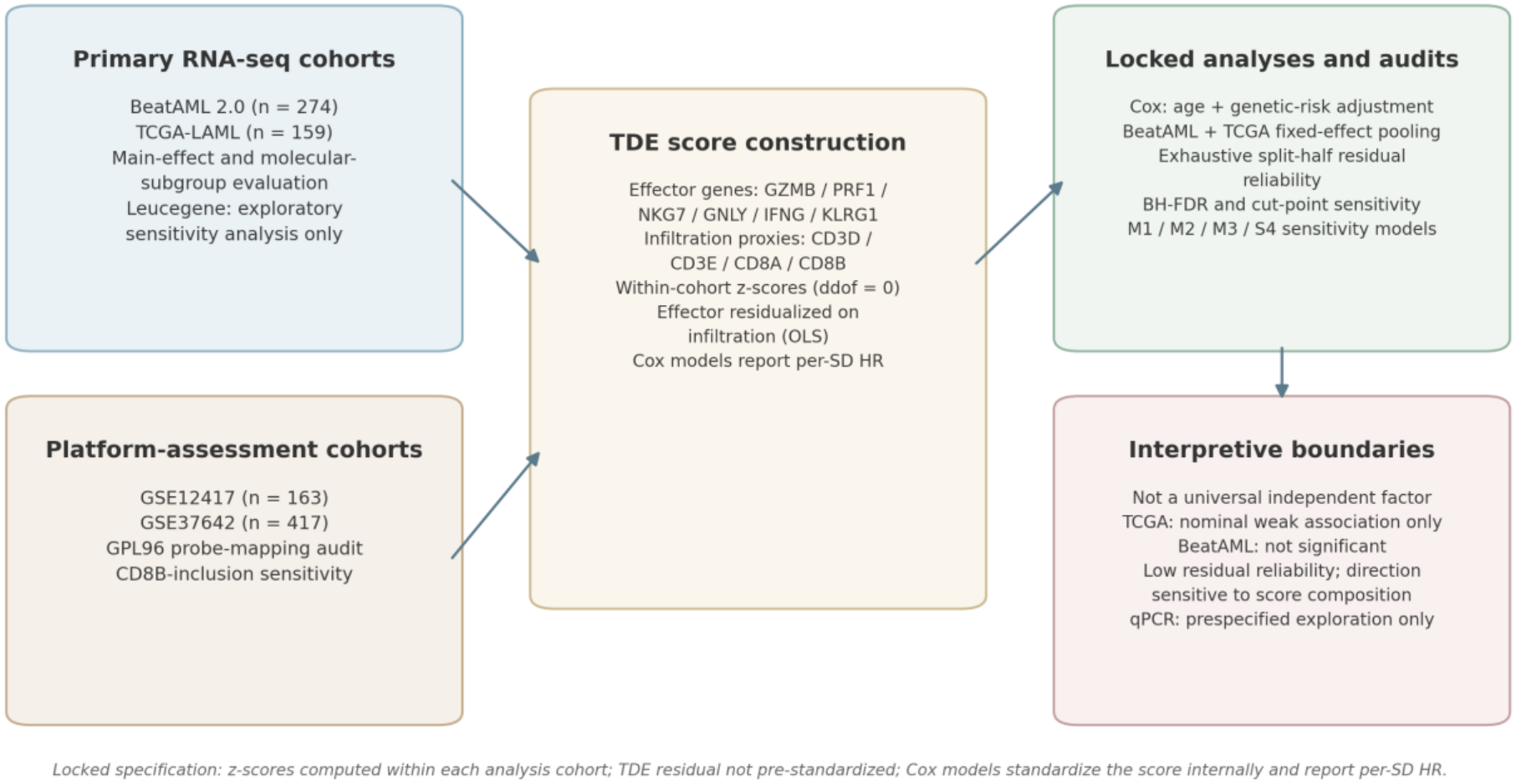
Study design and locked analysis workflow. BeatAML and TCGA are the primary RNA-seq cohorts; Leucegene serves only as a supplementary methodological caution; the U133A array cohorts are used for platform-detectability analysis; all scores were constructed within the locked cohort conventions.

**Fig. 2.**
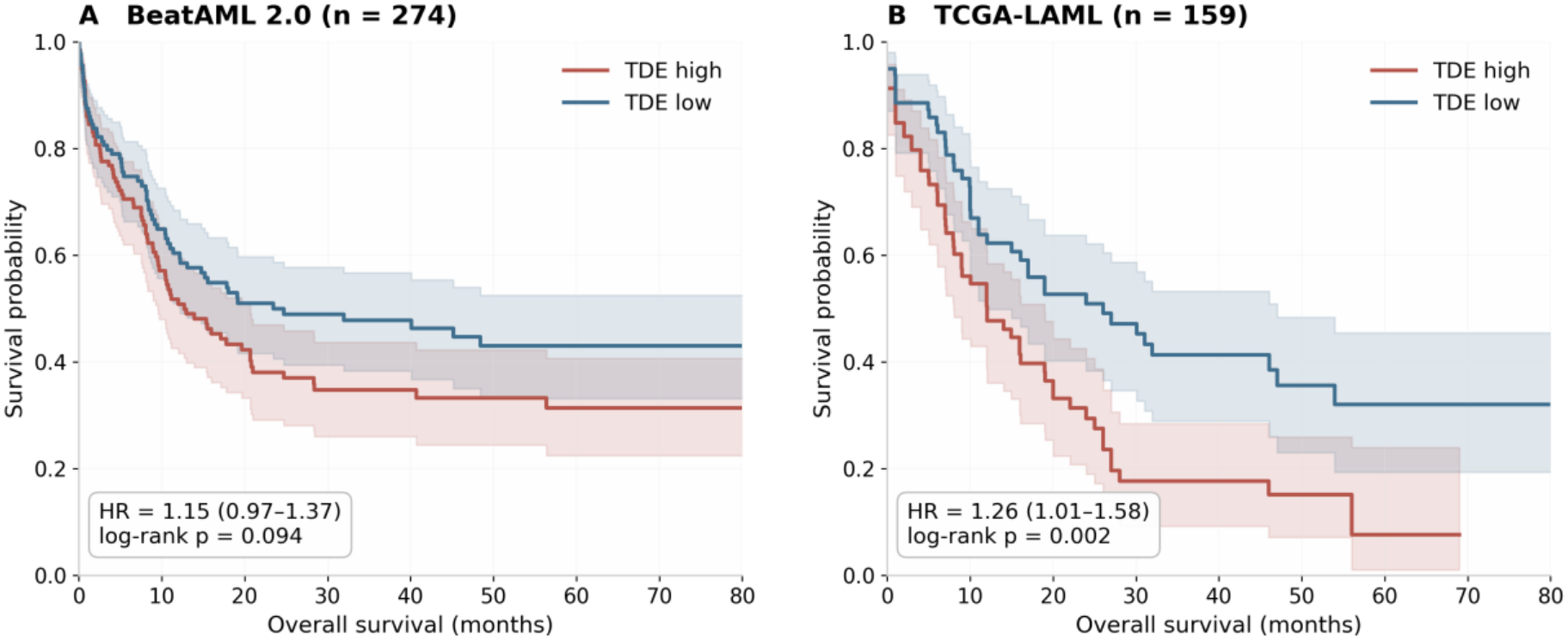
Kaplan–Meier analysis of the TDE score and overall survival. (A) BeatAML 2.0 locked cohort; (B) TCGA-LAML locked cohort. Stratified by the TDE median; the log-rank p values shown in the panels are unadjusted, and the unadjusted p = 0.002 in TCGA becomes p = 0.334 after adjustment for age and CALGB risk (see Results, “Primary analysis under the score-reliability floor”).

In TCGA, TDE showed a weak nominal association with worse OS (HR = 1.26, 95% CI 1.01–1.58, p = 0.041; n = 159, 101 events) but did not improve model discrimination (C-index 0.696 versus 0.696 for the base model; ΔC = −0.001). With Benjamini–Hochberg correction across only the two primary-cohort tests, the TCGA q value was 0.082; within the 12-test head-to-head family it was 0.163. Median OS was 12.0 months in the TDE-high group and 26.0 months in the TDE-low group (unadjusted log-rank p = 0.002); after adjustment for age and CALGB, however, the median-dichotomized HR was 1.24 (p = 0.334), and only the highest versus lowest quartile reached nominal significance (HR = 2.05, p = 0.019); the non-linearity tests of the quartile categorization and the cubic polynomial against the linear model were both non-significant (p = 0.466 and p = 0.385). The TCGA result therefore cannot be read as a robust dose–response, and it does not offset the fact that score reliability falls below the conventional floor.

### Mutation and genetic-risk subgroups: hypothesis generation only

Because TDE reliability is far below the conventional floor (only 0.224 in BeatAML), the results in this section do not constitute subgroup inference and serve only to generate hypotheses for future validation. Nominally, the NPM1-mutated subgroup had HR = 1.71 (95% CI 1.12–2.63, p = 0.013) with a TDE × NPM1 interaction p = 0.015; after Benjamini–Hochberg correction, however, the subgroup q value was 0.201 within the 15-test subgroup-association family and the interaction q value was 0.060 within the 4-test interaction family. The FLT3-ITD-positive subgroup showed a larger but non-significant effect estimate (HR = 1.44, p = 0.081), with interaction p = 0.033 and q = 0.067. The TP53 wild-type subgroup had p = 0.049 and q = 0.367. All 15 prespecified subgroup tests are listed in Table 3 (including each level of ELN2017, karyotype, and CALGB risk; Fig. 3); none reached the conventional FDR < 0.05, and they cannot be interpreted as established molecular-context dependence.

**Table 3.** All prespecified subgroup and interaction analyses (hypothesis-generating; not inferential)

| **Cohort/subgroup** | **n** | **Events** | **HR (95% CI)** | **p value** | **Subgroup BH q** | **Interaction p (BH q)** |
|---|---|---|---|---|---|---|
| BeatAML ELN2017 favorable | 107 | 35 | 1.07 (0.71–1.62) | 0.731 | 0.783 | — |
| BeatAML ELN2017 intermediate | 60 | 38 | 1.17 (0.81–1.69) | 0.397 | 0.541 | — |
| BeatAML ELN2017 adverse | 107 | 73 | 1.17 (0.93–1.47) | 0.182 | 0.389 | — |
| BeatAML NPM1 wild-type | 194 | 109 | 1.10 (0.91–1.33) | 0.335 | 0.502 | 0.015 (q = 0.060) |
| BeatAML NPM1 mutated | 80 | 37 | 1.71 (1.12–2.63) | 0.013 | 0.201 | 0.015 (q = 0.060) |
| BeatAML FLT3-ITD negative | 213 | 112 | 1.14 (0.94–1.40) | 0.186 | 0.389 | 0.033 (q = 0.067) |
| BeatAML FLT3-ITD positive | 61 | 34 | 1.44 (0.96–2.16) | 0.081 | 0.389 | 0.033 (q = 0.067) |
| BeatAML TP53 wild-type | 252 | 124 | 1.22 (1.00–1.48) | 0.049 | 0.367 | 0.323 (q = 0.430) |
| BeatAML TP53 mutated | 22 | 22 | 0.92 (0.59–1.43) | 0.718 | 0.783 | 0.323 (q = 0.430) |
| BeatAML normal karyotype | 137 | 74 | 1.16 (0.86–1.57) | 0.321 | 0.502 | — |
| BeatAML abnormal karyotype (non-complex) | 70 | 31 | 1.09 (0.78–1.54) | 0.604 | 0.756 | 0.662 (q = 0.662) |
| BeatAML complex karyotype | 62 | 39 | 1.26 (0.93–1.71) | 0.136 | 0.389 | 0.662 (q = 0.662) |
| TCGA CALGB favorable | 32 | 12 | 1.06 (0.62–1.84) | 0.825 | 0.825 | — |
| TCGA CALGB intermediate/normal karyotype | 96 | 66 | 1.22 (0.90–1.65) | 0.207 | 0.389 | — |
| TCGA CALGB adverse | 31 | 23 | 1.31 (0.87–1.98) | 0.193 | 0.389 | — |

Note: Subgroup BH q values are computed within the 15-test subgroup-association family and interaction BH q values within the 4-test interaction family; “—” indicates no prespecified interaction test for that subgroup variable. Karyotype data were missing for 5 patients (2 events), who were not included in the karyotype stratification. The karyotype interaction used a single merged abnormal-or-complex versus normal dummy (1 df; n = 269). The itemized list of all 15 subgroup and 4 interaction tests is provided in the supplementary material.

**Fig. 3.**
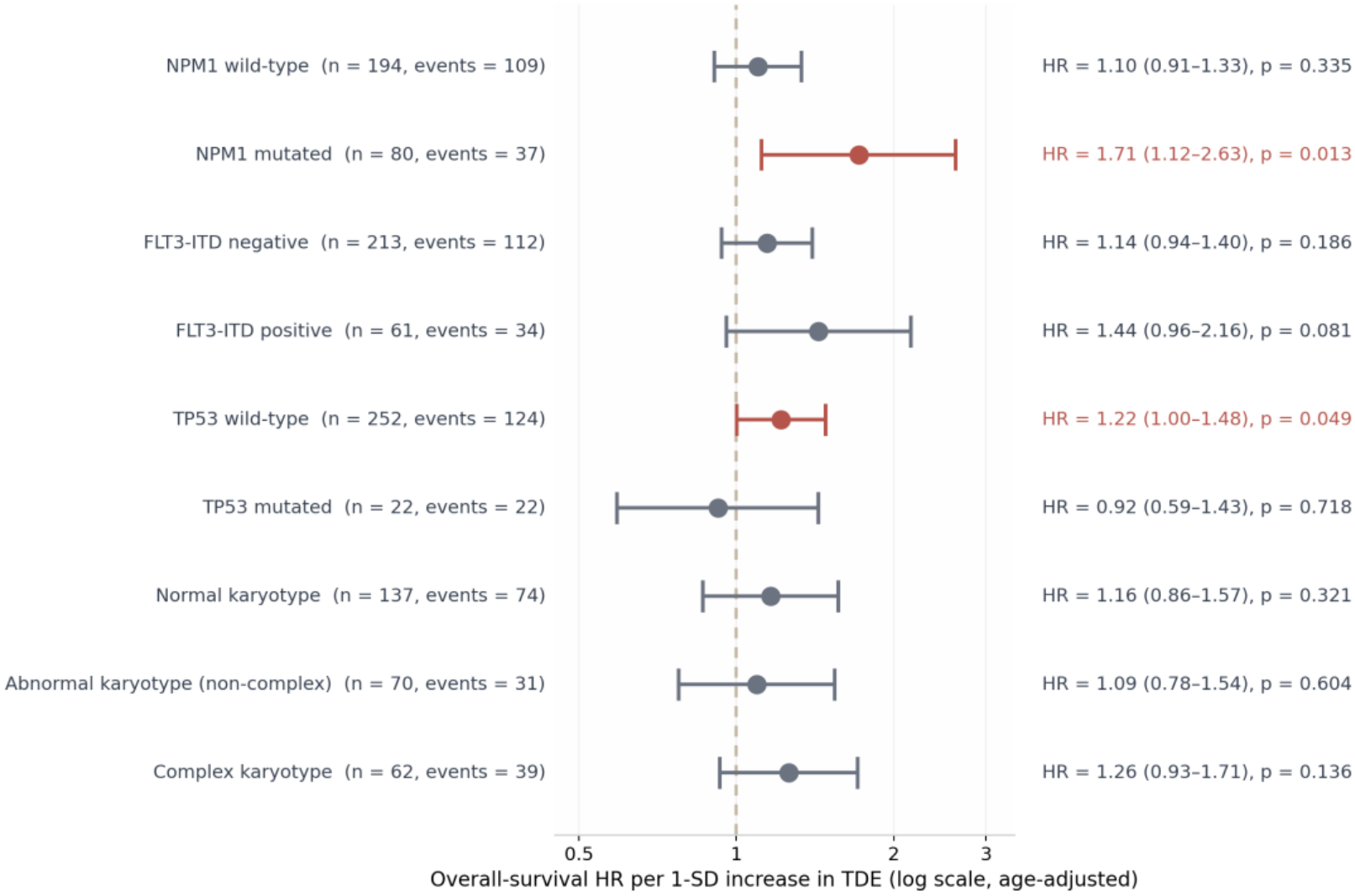
Mutation-subgroup analysis in the BeatAML locked cohort (hypothesis-generating). HRs are per 1-SD increase in TDE in age-adjusted models; subgroup and interaction p values are nominal and carry no independent inferential meaning.

Within the ELN or CALGB intermediate-risk groups, median TDE stratification did not significantly reclassify survival curves: log-rank p = 0.465 in the BeatAML ELN-intermediate group and p = 0.193 in the TCGA intermediate/cytogenetically-normal group (Fig. 4). This result is only a descriptive check under a low-reliability score and provides no evidence of reclassification value within intermediate-risk groups.

**Fig. 4.**
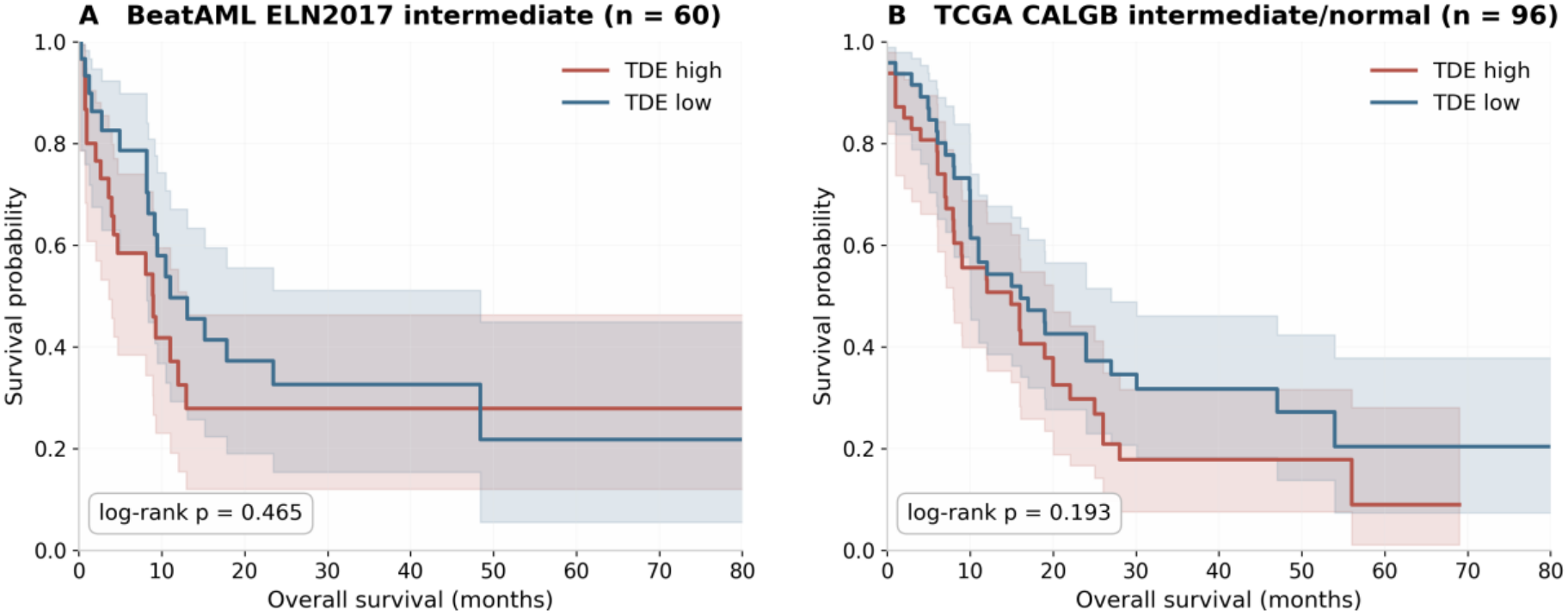
Kaplan–Meier analysis by median TDE within intermediate genetic-risk groups (descriptive). (A) BeatAML ELN2017 intermediate group; (B) TCGA CALGB intermediate/cytogenetically-normal group.

### Methodological sensitivity: residualization degrades reliability

Comparator reliabilities show that the low reliability of TDE is not an inevitable consequence of bulk RNA-seq or of the six chosen effector genes themselves (Table 4). In BeatAML, the median Spearman–Brown reliabilities of the T-cell infiltration proxy, uncorrected cyto6, and the 14-gene exhaustion signature were 0.923, 0.754, and 0.665, respectively, whereas the TDE residual fell to 0.224; the corresponding TCGA values were 0.929, 0.862, 0.746, and 0.507. Furthermore, the residual reliability can be written directly from the analytic formula [16]: with observed component correlations ρ of 0.794 and 0.792 in the two cohorts, substituting the component reliabilities gives analytic values of 0.205 (BeatAML) and 0.508 (TCGA), almost coinciding with the exhaustive observations of 0.224 and 0.507 (Fig. 5). The analytic expression shows that the reliability ceiling of a residual score is predetermined by the component reliabilities and the component correlation; the agreement between observed and analytic values indicates that the split-half estimators behave as theory expects, not that the phenomenon happens to recur across cohorts. This ceiling is highly sensitive to ρ: the observed component correlation of 0.794 in BeatAML already approaches the upper bound permitted by the two component reliabilities, √(0.754 × 0.923) ≈ 0.834, and the deattenuated true-score correlation is about 0.95; substituting the deattenuated correlation as the sensitivity limit, the formula returns a negative value (Fig. 5, sensitivity band)—that is, under this parameter combination a positive residual reliability is mathematically undefined and the residual already sits on the noise floor. In addition, at ρ ≈ 0.79, even if both component reliabilities reached 0.90, the residual-reliability ceiling would be only about 0.56. Mapping the analytic expression over the full (ρ, rYY) plane makes this boundary visible at a glance (Fig. 6): at ρ ≈ 0.79 the attainable region lies entirely below the conventional 0.70 floor once component reliabilities fall short of about 0.90, and the zero contour marks the noise floor that is approached as ρ nears the deattenuation ceiling. Thus, the finding that “residualization substantially reduces the stability of individual ranking” is not a cohort-specific accident but a mathematical consequence determined by the construct structure when two highly correlated components are linearly contrasted—the problem is not “poor gene choice”.

**Table 4.** Exhaustive split-half reliabilities of comparator signatures and TDE.

| **Cohort** | **Measure** | **No. of splits** | **Median split-half r** | **SB median (IQR)** | **SB full range** |
|---|---|---|---|---|---|
| BeatAML | TDE residual score | 30 | 0.126 | 0.224 (0.070–0.330) | −0.293–0.375 |
| BeatAML | T-cell infiltration proxy | 3 | 0.858 | 0.923 (—) | 0.886/0.923/0.933 |
| BeatAML | Cytotoxic 6-gene, uncorrected | 10 | 0.605 | 0.754 (0.736–0.779) | 0.589–0.827 |
| BeatAML | Exhaustion signature, 14 genes | 1716 | 0.499 | 0.665 (0.582–0.723) | 0.148–0.865 |
| TCGA | TDE residual score | 30 | 0.339 | 0.507 (0.454–0.556) | 0.162–0.609 |
| TCGA | T-cell infiltration proxy | 3 | 0.867 | 0.929 (—) | 0.928/0.929/0.956 |
| TCGA | Cytotoxic 6-gene, uncorrected | 10 | 0.757 | 0.862 (0.826–0.864) | 0.768–0.876 |
| TCGA | Exhaustion signature, 14 genes | 1716 | 0.595 | 0.746 (0.695–0.787) | 0.403–0.875 |

Note: SB denotes the Spearman–Brown conversion; IQR and full range are empirical sets over all feasible splits, not sampling confidence intervals; the infiltration proxy has only 3 feasible splits, so all values are listed and no IQR is reported. The SB conversion is used here only as a descriptive metric for relative comparison across signatures; tau-equivalence of the half-sets is not assumed.

**Fig. 5.**
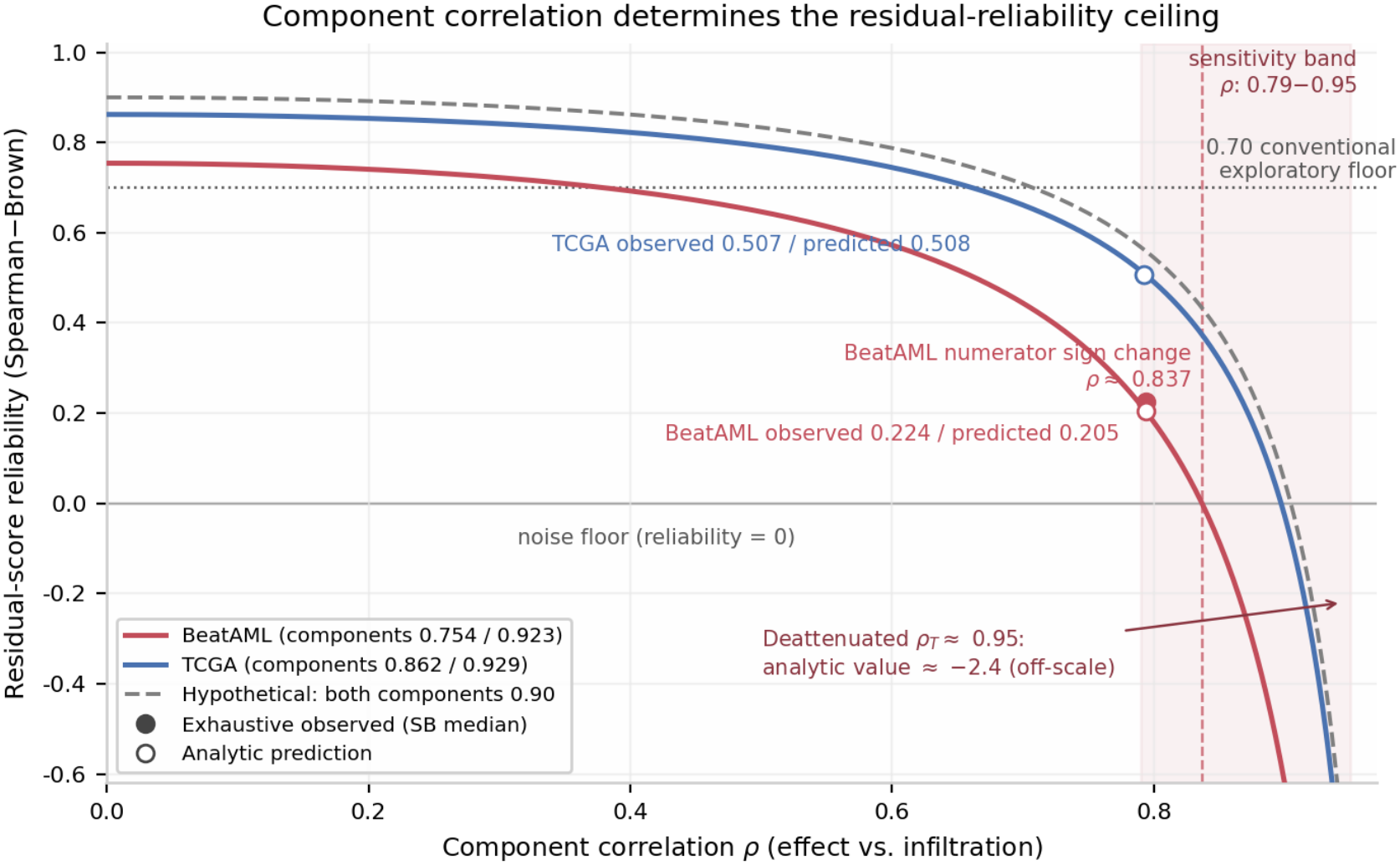
Component correlation determines the residual-reliability ceiling: analytic prediction curves and exhaustive observations. Curves are analytic predictions of the classical test theory formula [16] given component reliabilities; solid points are exhaustive split-half observed SB medians, and hollow points are analytic predictions; the horizontal dashed line marks the conventional 0.70 exploratory floor; the shaded band on the right is the sensitivity interval (observed ρ ≈ 0.79 to the deattenuated true-score correlation ρT ≈ 0.95). The BeatAML curve crosses zero within the band (numerator sign change at ρ ≈ 0.837), and substituting the deattenuated correlation gives an analytic value of about −2.4, which falls off-scale.

**Fig. 6.**
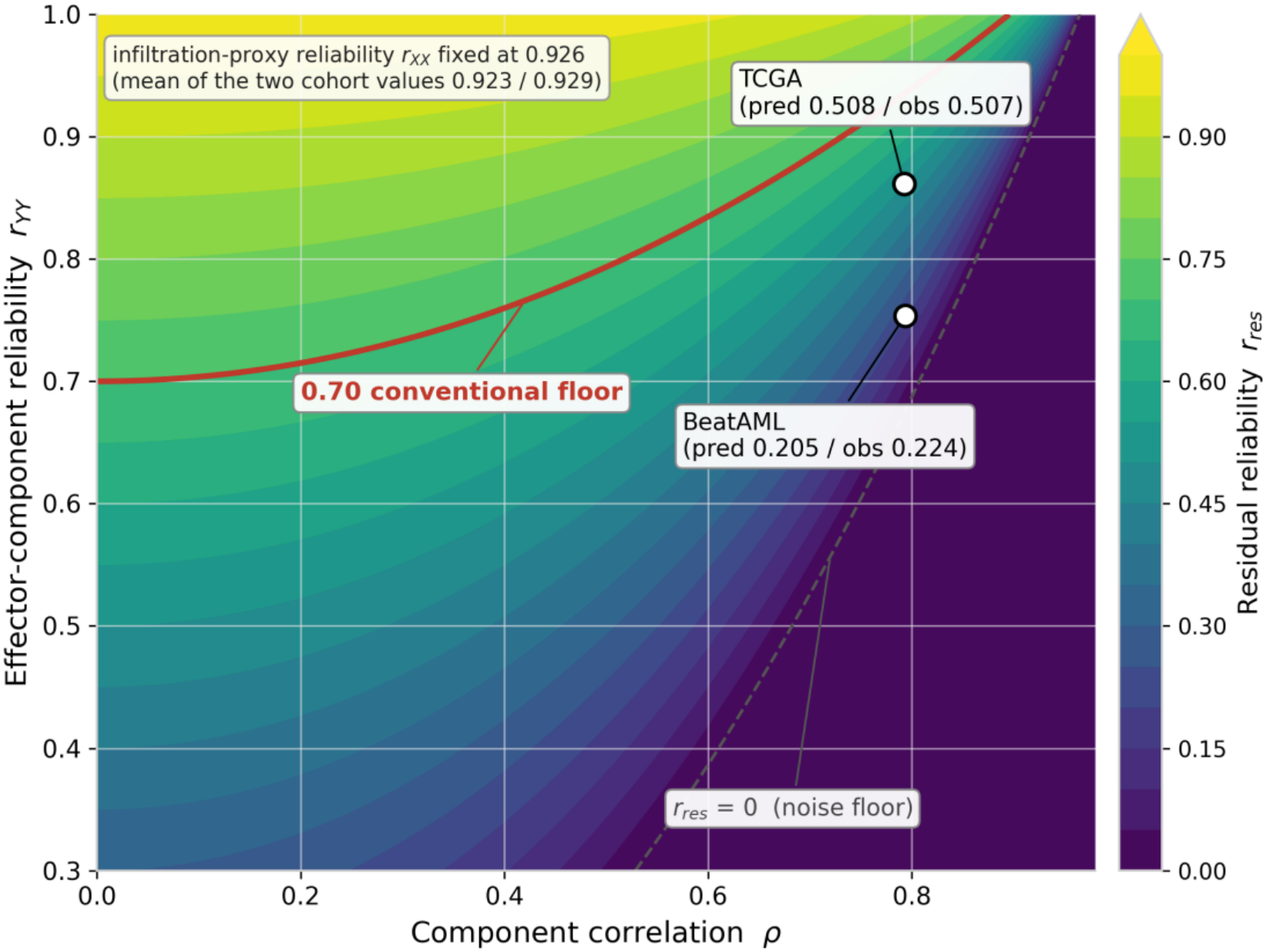
Analytic reliability surface of an infiltration-corrected residual score. Residual reliability rres = (rYY + ρ²rXX − 2ρ²)/(1 − ρ²) [16] as a function of the component correlation ρ (x-axis) and the effector-component reliability rYY (y-axis), with the infiltration-proxy reliability rXX fixed at 0.926 (mean of the two cohort values 0.923 and 0.929). The red contour marks the conventional 0.70 exploratory floor; the dashed contour marks rres = 0, below which the residual contains no signal (grey noise-floor region). White points mark BeatAML and TCGA at their observed (ρ, rYY); analytically predicted and exhaustively enumerated residual reliabilities are given in parentheses.

Sensitivity analyses showed that the TDE findings are not robust to all construction details (Table 5). In BeatAML, neither broad-panel residualization (M1) nor covariate adjustment (M2) was significant (HR = 1.15, p = 0.102; HR = 1.30, p = 0.072). In TCGA, M1 and M2 remained nominally significant (HR = 1.30, p = 0.021; HR = 1.51, p = 0.031), whereas the ssGSEA rank method (M3) showed only a trend (HR = 1.26, p = 0.062); after Benjamini–Hochberg correction of the 7 sensitivity tests, q values ranged from 0.071 to 0.102, none reaching the conventional FDR < 0.05.

**Table 5.** Methodological sensitivity and multiple-comparison correction under the locked convention.

| **Cohort** | **Method** | **n** | **HR (95% CI)** | **p value (BH q)** |
|---|---|---|---|---|
| BeatAML | M1 broad T-cell panel residualization | 274 | 1.15 (0.97–1.37) | 0.102 (0.102) |
| BeatAML | M2 cytotoxic + infiltration covariate adjustment | 274 | 1.30 (0.98–1.74) | 0.072 (0.084) |
| BeatAML | S4 z-scoring across all RNA samples | 274 | 1.25 (1.03–1.53) | 0.027 (0.071) |
| TCGA | M1 broad T-cell panel residualization | 159 | 1.30 (1.04–1.63) | 0.021 (0.071) |
| TCGA | M2 cytotoxic + infiltration covariate adjustment | 159 | 1.51 (1.04–2.18) | 0.031 (0.071) |
| TCGA | M3 ssGSEA rank residualization | 159 | 1.26 (0.99–1.61) | 0.062 (0.084) |
| TCGA | S4 z-scoring across all RNA samples | 159 | 1.25 (1.01–1.56) | 0.042 (0.074) |

Note: BeatAML M0 in Table 2 and M1 in Table 5 share the same HR and 95% CI at two decimals but arise from different unrounded estimates (M0: HR = 1.1502, p = 0.1154; M1: HR = 1.1527, p = 0.1019); they are not two p values for the same model.

### Head-to-head comparison with other T-cell-related signatures

In the same locked model framework, TDE was not the only or the most stable T-cell-related signal in the two cohorts (Table 6). In BeatAML, the 14-gene exhaustion signature (HR = 0.81, p = 0.008, BH q = 0.049) and the T-cell infiltration proxy (HR = 0.80, p = 0.003, BH q = 0.040) both pointed in a protective direction, whereas TDE was not significant. In TCGA, although TDE was the only nominally significant signature, its q value was 0.163 within the 12-signature test family. This pattern indicates that the direction and significance of bulk T-cell signals depend heavily on cohort composition and on whether infiltration correction is applied; on this basis, TDE cannot be claimed to outperform previous signatures.

**Table 6.** Head-to-head comparison of TDE with other T-cell-related signatures.

| **Signature** | **BeatAML HR (95% CI)** | **p value** | **TCGA HR (95% CI)** | **p value** |
|---|---|---|---|---|
| 14-gene exhaustion signature | 0.81 (0.69–0.95) | 0.008 | 0.95 (0.78–1.17) | 0.648 |
| Exhaustion signature (infiltration-corrected) | 0.97 (0.82–1.15) | 0.737 | 1.00 (0.79–1.28) | 0.974 |
| IS7 immune-senescence signature | 0.91 (0.79–1.06) | 0.226 | 1.00 (0.82–1.23) | 0.987 |
| 6-gene cytotoxic signal (uncorrected) | 0.89 (0.76–1.03) | 0.115 | 1.07 (0.87–1.31) | 0.524 |
| T-cell infiltration proxy | 0.80 (0.69–0.93) | 0.003 | 0.93 (0.76–1.15) | 0.522 |
| TDE (this study) | 1.15 (0.97–1.37) | 0.115 | 1.26 (1.01–1.58) | 0.041 |

Note: BeatAML IS7 was computed from the 6 available genes (KIR2DL1 missing); TCGA used the complete 7-gene IS7.

### No significant association between TDE and induction response

Among the 207 BeatAML patients with recorded induction response, 145 achieved complete remission and 62 were refractory. The difference in mean TDE between the two groups was not statistically significant (Welch t test, p = 0.782); after adjustment for age and ELN2017, each 1-SD increase in TDE corresponded to an odds ratio of 1.24 for complete remission (95% CI 0.88–1.74, p = 0.214). TDE therefore cannot serve as a predictor of induction-chemotherapy response at this stage; any potential association with outcome is better pursued along the prognostic dimension of “association with disease course and immune ecology”.

### Platform dependence: null U133A cohorts with a restricted dynamic range

Neither U133A array cohort detected a significant TDE–OS association under the locked 3-gene infiltration-proxy convention (Table 7, Fig. 7): GSE12417 HR = 1.01 (95% CI 0.84–1.22, p = 0.889; log-rank p = 0.863), with conclusions unchanged in the strict-AML sensitivity analysis; GSE37642 HR = 1.03 (95% CI 0.91–1.15, p = 0.672; log-rank p = 0.070). Conclusions were also unchanged after adding the two-probe CD8B mean: GSE12417 HR = 1.01 (p = 0.953) and GSE37642 HR = 1.03 (p = 0.600); both single-probe CD8B sensitivity analyses were likewise null.

**Table 7.** U133A array-platform analyses.

| **Cohort** | **n** | **Events** | **HR (95% CI)** | **p value** | **log-rank p** | **Cross-validated ΔC** |
|---|---|---|---|---|---|---|
| GSE12417 | 163 | 103 | 1.01 (0.84–1.22) | 0.889 | 0.863 | −0.008 |
| GSE12417 strict AML | 162 | 103 | 1.00 (0.83–1.21) | 0.970 | 0.992 | +0.005 |
| GSE37642 | 417 | 308 | 1.03 (0.91–1.15) | 0.672 | 0.070 | +0.001 |
| GSE12417 including CD8B | 163 | 103 | 1.01 (0.84–1.21) | 0.953 | 0.992 | — |
| GSE37642 including CD8B | 417 | 308 | 1.03 (0.92–1.16) | 0.600 | 0.231 | — |

Note: All Cox models on this page are adjusted for age (within-cohort z-scored). Cross-validated ΔC is the 5-fold cross-validated change in Harrell’s C-index when TDE is added to a base model containing age only; no feature selection was performed within folds, and fold assignment was not seed-locked because no CV estimate enters any main conclusion.

**Fig. 7.**
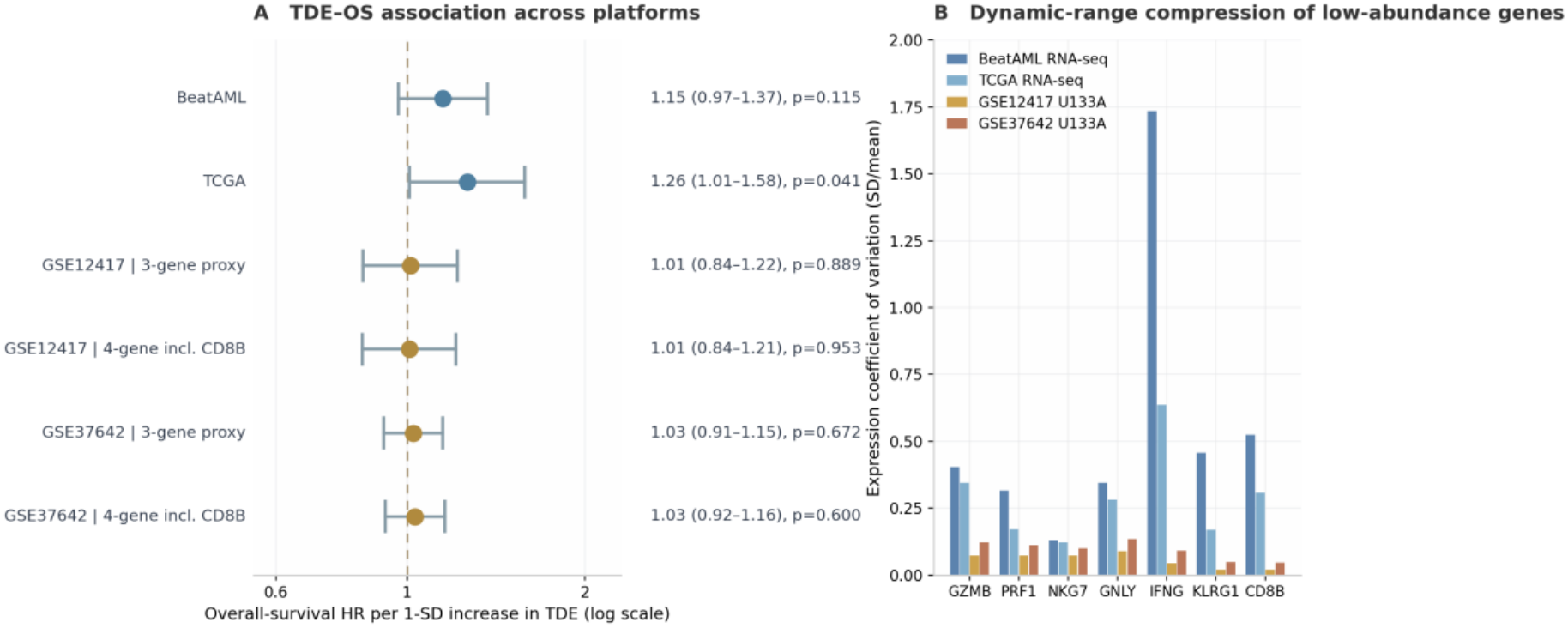
Platform dependence of the TDE signal. (A) Age-adjusted per-SD hazard ratios in the primary RNA-seq cohorts and in the U133A sensitivities with the 3-gene or CD8B-inclusive 4-gene infiltration proxy; (B) comparison of expression coefficients of variation of effector genes and CD8B across platforms.

Dynamic-range analysis suggests that the array null results most likely reflect a platform-sensitivity limitation rather than an independent refutation of the biological signal. Measured by the coefficient of variation, IFNG was 1.74 and KLRG1 0.46 in BeatAML RNA-seq, versus 0.64 and 0.17 in TCGA RNA-seq; in the two U133A cohorts, all seven transcripts were compressed to CVs of only 0.02–0.14 (IFNG 0.04–0.09; KLRG1 0.02–0.05; the two-probe CD8B mean 0.02–0.05). Once inter-individual differences in low-abundance effector transcripts and some infiltration markers are compressed, residualization lacks a resolvable signal base.

## Discussion

### Principal findings and interpretive boundaries

The core finding of this study is that the value of TDE lies not in becoming a new prognostic marker, but in clearly exposing a critical failure point of bulk residual-type immune scores. Under the unified locked convention, the TDE–OS association was weak, cohort-dependent, and highly sensitive to the unit and z-scoring conventions (Table 5); more importantly, the comparator-reliability analysis showed that uncorrected cyto6, the T-cell infiltration proxy, and the 14-gene exhaustion signature all retained moderate-to-high split-half consistency, whereas TDE collapsed after residualization, especially in BeatAML. TDE is best regarded as an exploratory immune-ecology readout and a methodological case showing that “residualization can destroy reliability”, not as a stable marker ready for clinical stratification. In other words: when the effector and infiltration components correlate at about 0.8, the reliability ceiling of a residual-type immune score is only about 0.2–0.5 under the realistic scenario of component reliabilities of 0.75–0.93; even if both component reliabilities reached 0.90, the ceiling would be only about 0.56. Such scores are unsuitable for individual-level prognostic stratification, and the problem is not gene selection.

These results also show how strongly the apparent signal depends on analytic conventions: reporting HRs per unstandardized residual unit while describing them as per-SD effects, and z-scoring genes across all RNA samples rather than the analysis cohort, jointly inflate the apparent effect size and the apparent cross-cohort consistency (Table 5). Even after unit and population conventions are locked, residual reliability, multiple comparisons, record-linkage mode, and platform dynamic range each remain sufficient to change the strength of conclusions. The overall protective signal in Leucegene is retained only as a record-linkage caution: unique-key matching and HMGA2 rank matching gave different apparent directions, suggesting that the record-linkage mode itself can manufacture the appearance of “validation”; because transplant dates are missing, we do not report transplant-related point estimates.

### Residual reliability and collinearity determine the interpretive boundary

A high TDE score indicates that, against an equal background of T-cell infiltration, effector molecules such as granzyme, perforin, IFNG, and KLRG1 are disproportionately elevated. In theory, this state could represent either effective anti-leukemia immune mobilization or the coexistence of terminal differentiation, restricted clonal renewal, and functional exhaustion. But the statistical orthogonality produced by residualization does not imply biological independence: in BeatAML and TCGA, cyto6 and infil4 correlate at about r = 0.79; in joint models, the cytotoxic signal points in an adverse direction while the infiltration proxy points in a protective direction. TDE is essentially a contrast between two highly correlated components and is highly sensitive to gene-set composition, the calibration population, and measurement error.

After exhaustively enumerating all 30 TDE splits, the median Spearman–Brown reliability was only 0.224 in BeatAML and 0.507 in TCGA. By contrast, the T-cell infiltration proxy, uncorrected cyto6, and the 14-gene exhaustion signature were all markedly more stable in both cohorts. This shows that the reliability collapse occurs mainly at the “effector mean–infiltration mean” residualization/contrast step, rather than bulk platforms being generally unable to measure T-cell signals. The analytic expression itself shows that, given the construct structure, the reliability ceiling is mathematically determined by the component correlation; the agreement between observed and analytic values only indicates that the split-half estimators work as theoretically expected and does not constitute independent validation of this mechanism (Fig. 5). Because the analytic expression contains no split-specific residualization coefficient, its near-coincidence with the exhaustive observations (0.205 vs 0.224 in BeatAML; 0.508 vs 0.507 in TCGA) further indicates that re-estimating the coefficient within each split is not what drives the reliability loss. Split-half reliability is an internal-consistency property of a formative index and does not satisfy the tau-equivalence and error-independence requirements of classical test theory; we therefore do not report attenuation-corrected point estimates, which could be misread as “the corrected true effect”.

### NPM1 mutation is a hypothesis to be tested, not a subgroup conclusion

The nominal adverse association of TDE was strongest in the NPM1-mutated subgroup, and the interaction test reached nominal significance; after Benjamini–Hochberg correction, however, the interaction q value was 0.060 and the subgroup q value 0.201; the FLT3-ITD interaction q value was 0.067. More importantly, this subgroup signal comes from a BeatAML score whose median reliability is only 0.224, with n = 80 and 37 events; with score reliability far below the conventional floor, it carries no subgroup-inferential meaning. The appropriate phrasing can only be: the NPM1-mutated context is a hypothesis to be prioritized in future institutional and external single-cell cohorts, not an effect modification already discovered.

### Platform dependence as a central methodological and translational limitation

The concordant null results in the two U133A cohorts, together with the compressed dynamic range of low-abundance effector genes, jointly suggest that the array platform cannot reliably detect the subtle expression differences on which TDE depends. Although CD8B has two probes on GPL96, the array results remained null whether the two-probe mean, single probes, or the maintained 3-gene infiltration proxy was used. The platform limitation is therefore mainly expressed as dynamic-range compression of low-abundance transcripts, rather than the absence of CD8B itself.

### Clinical translation path: the 9-gene qPCR panel for exploratory validation only

The translatable form of TDE is a targeted qPCR panel of the six effector genes (GZMB, PRF1, NKG7, GNLY, IFNG, KLRG1) plus three infiltration genes (CD3D, CD3E, CD8A); current public-cohort evidence is insufficient to support direct use in clinical risk stratification, but is sufficient to support an exploratory validation with a prespecified convention in a retrospective institutional cohort. If CD8B is added in the future, it should be a prespecified extended panel or sensitivity score, not a post-hoc replacement of the primary score.

Institutional validation should achieve at least five things: first, pre-lock the analysis cohort, reference genes, z-scoring, and residualization units; second, report both the 9-gene primary score and the CD8B-inclusive extended score, with the dynamic range and lower limit of detection for each target; third, prespecify stratification by ELN2022, NPM1/FLT3-ITD status, and transplant eligibility; fourth, before inspecting outcomes, specify the reliability threshold, BH-FDR, and the transplant time-dependent/landmark plan, with no subgroup inference if reliability is inadequate; and fifth, separate outcomes into OS, event-free survival, and induction response, avoiding the conflation of prognosis with prediction.

### Limitations

First, this is a retrospective analysis of public data and cannot establish causality. Second, bulk transcriptomes cannot identify the exact cell subset to which the TDE signal corresponds; single-cell or spatial data are needed. Third, although the locked convention was specified before the final analyses were run, it remains a post-hoc methodological choice and cannot fully eliminate selective reporting. Fourth, split-half reliability reflects the internal consistency of a formative score rather than true biological validity; although we enumerate all feasible splits exhaustively, it still cannot prove that the score measures the intended biological construct. Fifth, transplant dates are unavailable in BeatAML and TCGA, and Leucegene has only binary transplant status, so immortal time bias cannot be handled; we therefore report no transplant-related point estimates in the main text. Sixth, Leucegene survival information was reconstructed by record linkage, and 114 patients were matched by HMGA2 expression rank; this rank-matched portion effectively allocates follow-up according to expression level (a data-driven survival allocation) and is therefore best read as a negative control for record-linkage practice, not as independent validation. Seventh, subgroup, interaction, sensitivity, and head-to-head comparisons involve multiple testing, and q values depend on the defined test families. Eighth, the dynamic-range comparison across array cohorts spans different quantification scales and can only be interpreted descriptively. Ninth, BeatAML’s IS7 lacks KIR2DL1, leaving a minor gene-set incompleteness in the head-to-head comparison. Tenth, patient-level resampling (for example, bootstrap refitting of the residualization coefficient) was not performed; split-half reliability partitions genes rather than patients and therefore does not capture patient-level estimation variability.

## Conclusions

This study indicates that bone-marrow TDE is not suitable for individual-level prognostic stratification or clinical translation; at this reliability, whether its cohort-level association reflects a true biological signal remains unresolved and requires higher-reliability measurement. Rather, it is a case that exposes the failure mechanism of bulk residual-type immune scores.

Under a locked, unit-consistent analytic convention, the association was non-significant in BeatAML and only weakly nominally significant in TCGA, and did not remain robust after multiple-comparison correction; comparator reliabilities and the analytic model jointly show that residualization, rather than bulk T-cell measurement itself, is the principal reliability bottleneck, and that this bottleneck is mathematically predetermined by the component correlation. Leucegene serves only as a record-linkage caution, and transplant-related results are not point-estimated because transplant dates are missing. NPM1 mutation is only a molecular context worthy of prioritized validation; the 9-gene qPCR panel can proceed only to exploratory validation under a prespecified convention, a prespecified reliability threshold, and a multiple-comparison plan.

## Data Availability

The source data are openly available. BeatAML 2.0 can be located via the BeatAML data portal (vizome.org); TCGA-LAML via the NCI Genomic Data Commons (portal.gdc.cancer.gov); Leucegene, GSE12417 and GSE37642 via the NCBI Gene Expression Omnibus (ncbi.nlm.nih.gov/geo). Processed data and analysis code are archived at Zenodo (concept DOI 10.5281/zenodo.24764405; version of record 10.5281/zenodo.24816816).

## Abbreviations

AML: acute myeloid leukemia
BH: Benjamini–Hochberg
CALGB: Cancer and Leukemia Group B
CI: confidence interval
CN-AML: cytogenetically normal AML
ELN: European LeukemiaNet
FDR: false discovery rate
HR: hazard ratio
IQR: interquartile range
IS7: 7-gene immune-senescence signature
KM: Kaplan–Meier
OR: odds ratio
OS: overall survival
qPCR: quantitative polymerase chain reaction
RPKM: reads per kilobase per million mapped reads
RSEM: RNA-seq by expectation-maximization
SB: Spearman–Brown
SD: standard deviation
ssGSEA: single-sample gene set enrichment analysis
TDE: terminal-differentiated effector

## Declarations

## Ethics approval and consent to participate

Not applicable. This study is a retrospective methodological re-analysis of publicly available, de-identified transcriptomic and clinical datasets; no new human participants were recruited and no individually identifiable data were accessed.

## Consent for publication

Not applicable.

## Availability of data and materials

All data analyzed in this study were obtained from public databases or published supplementary materials (BeatAML 2.0 via cBioPortal; TCGA-LAML via UCSC Xena; GSE12417 and GSE37642 via GEO; Leucegene project data via GSE232130). A repository-style supplementary package—including locked sample lists, analysis gene-expression matrices, score outputs, main and sensitivity results, itemized test lists for each Benjamini–Hochberg family, Leucegene matching strata, GPL96 probe mapping, CD8B sensitivity analyses, all reliability split details, the analytic-versus-observed residual-reliability comparison, and reproducible analysis scripts—is deposited in the Zenodo long-term archive (https://doi.org/10.5281/zenodo.24764405) and is also submitted with this manuscript as supplementary material.

## Use of AI

During the preparation of this manuscript, the authors used large language model tools for language editing, polishing, and formatting of the text. These tools were not used to generate scientific data, analyses, or conclusions, and the authors take full responsibility for the content and integrity of this work.

## Authors’ contributions

J.W.: Conceptualization, Methodology, Software, Formal analysis, Investigation, Data curation, Writing – original draft, Visualization. H.L.: Methodology, Validation, Investigation, Writing – review & editing. H.W.: Conceptualization, Supervision, Writing – review & editing, Project administration. F.Z.: Conceptualization, Methodology, Supervision, Writing – review & editing.

## Acknowledgements

The authors thank the investigators of BeatAML, TCGA, Leucegene, and the GEO contributing groups for making their data publicly available.

## Biographical Notes

1. Jingang Wang, MM, is a clinician and PhD candidate at Wuhan University, China, practicing at Yichang Central People’s Hospital. His research focuses on minimal residual disease and the immune microenvironment in acute myeloid leukemia.
2. Hongfang Lu, MM, is a physician at Yichang Central People’s Hospital, China Three Gorges University, China. Her research centers on evidence synthesis and systematic reviews in clinical hematology.
3. Haiyan Wang, MD, is Associate Chief Physician in the Department of Hematology, Yichang Central People’s Hospital, China Three Gorges University, China. Her research focuses on acute myeloid leukemia and hematopoietic stem cell transplantation.
4. Fuling Zhou, MD, PhD, is Professor and Director of the Department of Hematology, Zhongnan Hospital of Wuhan University, Wuhan, China. Her research focuses on acute myeloid leukemia, multiple myeloma and novel immunotherapies.

## CRediT Author Statement

Jingang Wang: Conceptualization, Methodology, Software, Formal analysis, Investigation, Data curation, Writing – original draft, Visualization.

Hongfang Lu: Methodology, Validation, Investigation, Writing – review & editing.

Haiyan Wang: Conceptualization, Supervision, Writing – review & editing, Project administration.

Fuling Zhou: Conceptualization, Methodology, Supervision, Writing – review & editing.

